# Pathway Genetic Risk Scores to Dissect COPD heterogeneity

**DOI:** 10.64898/2026.12.01.26367362

**Authors:** Matthew Moll, Jing Chen, Junsun Yu, Courtney Tern, Chengyue Zhang, Edwin K. Silverman, Anna L. Guyatt, Ian P. Hall, Louise V. Wain, Nick Shrine, Martin D. Tobin, Michael H. Cho

**Affiliations:** Channing Division of Network Medicine, Brigham and Women’s Hospital, Boston, MA; Division of Pulmonary and Critical Care Medicine, Brigham and Women’s Hospital, Boston, MA; Section on Pulmonary, Allergy, Critical Care, and Sleep Medicine, Veterans Affairs Boston Healthcare System, West Roxbury, MA; Harvard Medical School, Boston, MA; Division of Public Health and Epidemiology, School of Medical Sciences, University of Leicester, Leicester, UK; Leicester National Institute for Health and Care Research, Biomedical Research Centre, Glenfield Hospital, Leicester, UK; NIHR Nottingham Biomedical Research Centre & Biodiscovery Institute, University of Nottingham, UK

## Abstract

**Background:** Chronic obstructive pulmonary disease (COPD) is characterized by both emphysema and airway wall thickening on CT. Genome-wide polygenic risk scores capture COPD genetic risk and associate with these measures, but lack biological specificity. Pathway-specific genetic risk scores (pGRSs) may better link CT measures to underlying mechanisms.

**Methods:** We analyzed 10,013 COPDGene and 1,858 ECLIPSE participants with smoking exposure, genotyping, spirometry, and chest CT data. We tested twenty-nine pGRSs from a multi-ancestry genome-wide association study for association with airway (Pi10, wall area percent [WA%]) and emphysema (%LAA < −950 HU, Perc15) metrics using multivariable linear regression and random-effects meta-analysis. Significant pathways were further evaluated for proteomic associations in the UK Biobank.

**Results:** In meta-analysis of European ancestry participants, 21 pathways were associated with at least one CT phenotype, yielding 39 significant associations (FDR < 0.05). Seven pathways were linked to airway measures, including the receptor tyrosine kinase signaling pGRS with increased WA% (β = 0.526, 95% CI 0.276–0.776, adj. p = 3.33×10). Twenty pGRSs were associated with emphysema measures. Combined genetic and proteomic analyses implicated β1 integrin and extracellular matrix pathways in emphysema, highlighting ITGAV/αvβ6 integrin-mediated regulation of TGF-β signaling and fibroinflammatory responses. Proteomic analyses identified 27 proteins across 19 pathways, with the most frequent associations being ITGAV, ITGA2, and AGER.

**Conclusions:** pGRSs identify biologically distinct pathways linked to COPD subtypes and imaging phenotypes, providing mechanistic insight beyond traditional PRS and supporting pathway-informed precision medicine approaches.

## Introduction

Chronic obstructive pulmonary disease (COPD) remains a leading cause of global morbidity and mortality^1^. This condition is highly heterogeneous, with variability in susceptibility, emphysema development, airway disease, symptoms, exacerbation rates, and mortality^2^. Numerous classification systems have been proposed to categorize or subtype individuals with COPD, and a universally accepted framework for subtyping does not yet exist^3^. However, an increasing body of evidence suggests that individuals with COPD demonstrate heterogeneity across a continuum of airway pathology and emphysema^4^. Computed tomography (CT) offers a non-invasive means to quantitatively characterize these disease phenotypes in vivo.

Airway disease is primarily associated with airway wall thickening and luminal narrowing, reflecting structural airway remodeling. These changes can be quantified using computed tomography (CT)-based metrics such as wall area percentage (WA%)^5^ and the square root of wall area at a standardized airway size (Pi10)^6^. In contrast, emphysema is characterized by destruction of alveolar tissue and enlargement of distal airspaces. On CT imaging, this manifests as regions of abnormally low lung attenuation. Quantitative measures of emphysema rely on densitometry-based assessment of these low attenuation areas, including the percentage of lung voxels with attenuation values below −950 Hounsfield units (%LAA < −950 HU)^5^, the 15th percentile of the lung attenuation histogram (Perc15)^7^, and regional distribution metrics such as the ratio of upper-lobe to lower-lobe emphysema^8^.

A substantial portion of the risk for developing COPD is attributed to genetic factors^9,10^. To assess an individual’s genetic risk, genome-wide association studies (GWAS) can be utilized, and the cumulative effects of genetic variants can be calculated through polygenic risk scores (PRSs)^11^. While a previously developed COPD PRS has demonstrated associations with various COPD-related spirometry and CT imaging phenotypes^12^, a significant limitation of this approach is that all variants are combined into one score, limiting its ability to distinguish the effect of different biological pathways on disease risk.

Recently, Shrine *et al*. conducted the largest GWAS of lung function in a multi-ancestry population^13^. The authors identified genetic variants, mapped them to specific genes and pathways, and developed pathway-specific genetic risk scores (pGRSs) to enhance biological interpretability. However, it remains unknown whether these pGRSs are associated with quantitative CT measures of airway pathology (Pi10, WA%) and emphysema (% LAA < - 950 HU, Perc15), corresponding to airway-predominant or emphysema-predominant disease phenotypes, respectively. We hypothesize that pGRSs can reveal genetically implicated biological pathways associated with CT-derived measures of airway pathology and emphysema in two cohorts of individuals who smoked.

## Methods

### Study populations

Study participants were from two cohorts: the Genetic Epidemiology of COPD (COPDGene)^14^ and the Evaluation of COPD Longitudinally to Identify Predictive Surrogate Endpoints (ECLIPSE)^15^ studies. COPDGene included self-described African American (AA) and non-Hispanic white (NHW) participants, whereas the majority of ECLIPSE participants were white. Both cohorts were intentionally enriched for individuals who smoke and COPD cases. Ethical approval for this study was obtained from the Mass General Brigham IRB. For this analysis, we included participants with available genotyping data, spirometry results, and CT-derived lung measurements. Given that polygenic risk prediction for COPD and lung function performs less well in non-European ancestries, our primary focus was on the European ancestry participants in both cohorts.

The UK Biobank Pharma Proteomics Project (UKB-PPP)^16^ was used to gain biological insight into the proteomic alterations associated with the pGRSs. Briefly, the UKB-PPP characterized the plasma proteomic profiles for 2,923 proteins using the Olink platform across 54,219 individuals.

### Spirometry tests and CT imaging

All participants underwent post-bronchodilator spirometry tests that met the American Thoracic Society/European Respiratory Society standards^17^. Forced expiratory volume in 1s expressed as a percent of the predicted value (FEV_1_% predicted) was calculated using the Global Lung Initiative Global reference equation^18^. Chest CT scans were performed using multi-detector volumetric CT, with airway and emphysema measures obtained as previously described^14,19^. For airway pathology, two metrics were evaluated: (i) the square root of wall area of a hypothetical airway with an internal perimeter of 10 mm (Pi10)^6^, which provides a standardized metric of airway wall thickness, with higher Pi10 values suggesting airway remodeling and inflammation; and (ii) the mean wall area percent (WA%)^5^, defined as the ratio of wall area to total airway area, serves as an indicator of wall thickening relative to the airway lumen, with increased WA% potentially associated with obstructive airway disease. For emphysema severity, we assessed (i) the percentage of lung voxels with attenuation values below -950 Hounsfield units on inspiratory CT scans (% low attenuation area, or % LAA^5^< -950 HU), a quantitative marker of emphysematous changes, where higher values indicate more extensive disease; and (ii) the 15^th^ percentile point of the lung density histogram (Perc15)^20^, which serves as a sensitive marker of parenchymal destruction, with lower values reflecting greater emphysema severity. In COPDGene, we additional examined the ratio of upper-to-lower lobe emphysema^8^.

### Pathway Genetic Risk Score (pGRS) calculations

Shrine *et al*. identified 28 pathways enriched (FDR < 1×10^−5^) from 559 prioritized genes in a multi-ancestry lung function GWAS^13^ (**Table S1**). Gene prioritization was based on multiple variant-to-gene linking strategies that integrated functional genomics and multi-omics resources. Each pathway was annotated using genetic variants implicating the prioritized genes included in that pathway, with pathway GRSs ranging from 18 to 190 variants. In COPDGene and ECLIPSE, the pGRSs were calculated using weights estimated from the multi-ancestry meta-regression for the ratio of forced expiratory volume in 1s to forced vital capacity (FEV_1_/FVC)^13^ and were scaled to represent the effect per 10 alleles in the association analyses. All the pGRSs were aligned so that higher scores indicated lower FEV_1_/FVC and higher COPD risk.

### Statistical analysis

All analyses were completed in R v4.3.3. Benjamini-Hochberg (BH)^21^ false discovery rate (FDR)-adjusted p-values < 0.05 were considered statistically significant for all analyses.

#### Overview of study design

A schematic of the study design is shown in Figure 1. Multi-ancestry pGRSs were initially developed by Shrine et al. -- the largest multi-ancestry GWAS of lung function to date^13^. Meta-regression coefficients from this study were used to derive weights for constructing pGRSs in the COPDGene and ECLIPSE cohorts. In both cohorts, associations between pGRSs were tested with airway and emphysema CT imaging measures, and then meta-analyzed to prioritize pGRSs. The prioritized pGRSs were tested for association with Olink-derived plasma proteomic levels in the UK Biobank Pharma Proteomics Project.

**Figure 1.**
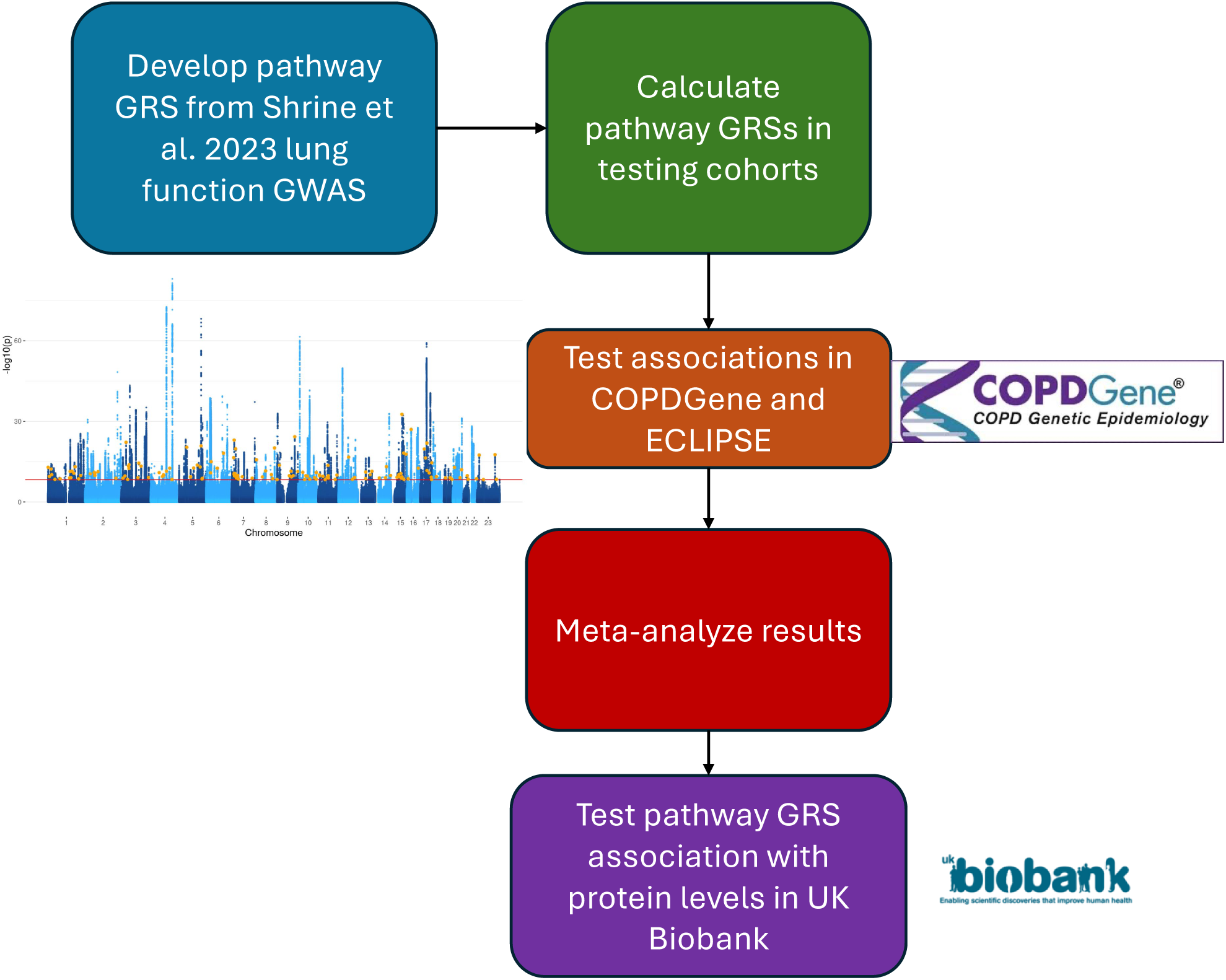
Schematic of study design. Pathway GRSs (pGRSs) were developed in Shrine et al.^13^ based on a multi-ancestry GWAS of lung function and calculated in COPDGene and ECLIPSE using meta-regression coefficients. In both cohorts, pathway GRS associations were tested in multivariable models with COPD subtype-specific outcomes related to emphysema and airway wall thickness. Meta-analysis was used to prioritize pGRSs. Significantly associated pGRSs were then tested in ECLIPSE and for association with proteomic levels in UK Biobank. GRS = genetic risk score. COPDGene = Genetic Epidemiology of COPD. ECLIPSE = Evaluation of COPD Longitudinally to Identify Predictive Surrogate Endpoints study.

#### Outcomes

Outcomes were grouped according to clinically defined subtype-related quantitative CT measures of airway pathology and emphysema. Detailed descriptions of these measures are provided above. Airway pathology-related measures were Pi10 and WA%. Emphysema-related measures were percent low-attenuation area below −950 Hounsfield units (%LAA < −950 HU) and the 15th percentile density (Perc15). In COPDGene, we additionally examined the upper lobe–to–lower lobe emphysema ratio.

#### Predictors

Pathway GRSs (pGRSs) are used as predictors in each model. Each pGRS was oriented to represent lower FEV_1_ (i.e., worse lung function).

#### Models and specifications

All variables were assessed for normality using visual inspection of histograms. Based on these assessments, we log-transformed %LAA < -950 HU to meet central limit theorem assumptions. We applied linear regression models, adjusting for age, sex, smoking status, pack-years of smoking, CT scanner, and principal components of genetic ancestry. We performed a random-effects inverse variance-weighted meta-analysis between COPDGene NHW and ECLIPSE to prioritize pGRSs using the metafor R package and constructed forest plots to visualize results.

#### Proteomic analysis

Details of sample processing and proteomic measurement quality control in UK-PPP are described elsewhere^16^. We conducted pGRS-protein association analyses in European participants with complete information on all the covariates and spirometry measures (ancestry and spirometry quality control described in^13^). Relative protein abundancies were log-transformed prior to analysis. From the list of pGRSs that significantly associated with CT measurements, we performed pGRS-protein association analyses of Olink proteomic data for 2,923 proteins from UK Biobank, adjusting for age, sex, protein assay batch, UKB genetic array and the first 10 genetic principal components.

#### Secondary and sensitivity analyses

We examined Pearson correlation coefficients between all pGRSs in COPDGene. As secondary analyses, we examined whether pGRSs were associated with FEV_1_ decline, all-cause mortality, and prospective exacerbations using multivariable models, adjusting for age, sex, smoking status, pack-years of smoking, and principal components of genetic ancestry. We additionally adjusted for baseline FEV_1_ for FEV_1_ decline and mortality or number of exacerbations in the last 12 months for prospective exacerbations. FEV_1_ decline in COPDGene was defined as the 5-year follow up time point minus the baseline, divided by the time in years (mL/year). In ECLIPSE, FEV_1_ decline was modeled as the slope of the best fit line for up to six time points over 3 years of follow up (also mL/year)^22^. In UK Biobank, we performed additional sensitivity analyses adjusting for smoking status.

To evaluate heterogeneity in pathway-specific genetic susceptibility, we compared pGRSs across individuals in COPDGene. Scores were standardized within the study population to facilitate comparisons across pathways. We visualized individual-level pGRS profiles across pGRSs associated with emphysema measures in both cohorts to illustrate differences in relative genetic risk across biological pathways, and calculated correlation with Pearson correlation coefficients.

## Results

### Demographics

A total of 10,013 participants from COPDGene (3,300 AA and 6,713 NHW) and 1,858 participants from ECLIPSE were included in the analysis (**Table 1**). Compared with COPDGene, ECLIPSE participants had lower spirometry values and greater emphysema. Differences in CT imaging measures between the cohorts have been reported previously, even after matching for anthropometric and spirometry variables, likely related at least in part to differences in CT protocols and analytical software^23^.

**Table 1:** Characteristics of study participants. Computed tomography (CT) measures of airway pathology (square root of wall area of a hypothetical airway with an internal perimeter of 10 mm (Pi10)^2^ and mean wall area percent (WA%)^3^) and emphysema (% low attenuation area (LAA) < -950 Hounsfeld units (HU)^3^ and 15th percentile of the lung density histogram on inspiratory CT scans (Perc15)^4^) were the primary outcomes in this study. COPDGene = Genetic Epidemiology of COPD study. ECLIPSE = Evaluation of COPD Longitudinally to Identify Predictive Surrogate Endpoints study. NHW = non-Hispanic white. AA = African American. All ECLIPSE participants are NHW. FEV_1_ = forced expiratory volume in 1 second. FEV_1_/FVC = FEV_1_/forced vital capacity. SD = standard deviation.

| Characteristic | *COPDGene AA* | *COPDGene NHW* | *ECLIPSE* |
|---|---|---|---|
| n | 3300 | 6713 | 1858 |
| Age in years (mean (SD)) | 54.62 (7.23) | 62.01 (8.85) | 63.14 (7.52) |
| Sex (No. %, female) | 1454 (44.1) | 3199 (47.7) | 625 (33.6) |
| Current smoking (No. %) | 2643 (80.1) | 2636 (39.3) | 641 (34.5) |
| Pack-years of smoking (mean (SD)) | 38.25 (21.55) | 47.18 (25.99) | 48.92 (27.75) |
| FEV<sub>1</sub> % predicted (mean (SD)) | 73.17 (21.40) | 77.82 (27.49) | 52.20 (22.53) |
| FEV<sub>1</sub>/FVC (mean (SD)) | 0.72 (0.14) | 0.64 (0.17) | 0.47 (0.15) |
| Pi10 (mean (SD)) | 2.37 (0.61) | 2.35 (0.61) | 4.40 (0.20) |
| WA % (mean (SD)) | 51.03 (8.68) | 51.09 (8.47) | 65.56 (4.10) |
| % LAA < -950 HU (mean (SD)) | 3.81 (7.67) | 7.55 (10.48) | 17.44 (12.57) |
| Perc15 (mean (SD)) | -901.70 (33.21) | -923.17 (28.76) | -951.09 (50.77) |

### Association of pGRSs with measures of emphysema and airway pathology in NHW participants

In meta-analyses of NHW participants from COPDGene and ECLIPSE, we identified 21 pathways associated with at least one CT-derived metric, including 39 significant pGRS and outcome associations at P_BH-adjusted_ < 0.05 (**Figure 2**, **Table S2**). 99 out of 116 (85.3%) associations had concordant directions of effects between COPDGene NHW and ECLIPSE, with a Pearson correlation coefficient of 0.784 (p < 2.2 × 10^-16^). Seven pathways showed significant associations with airway pathology-related metrics (either Pi10 or WA%): ‘Signal transduction’, ‘Extracellular matrix organization’, ‘Elastic fibre formation’, ‘Molecules associated with elastic fibres’, ‘Signaling by Receptor Tyrosine Kinases’, ‘Focal adhesion homo sapiens human’, and ‘O-glycosylation of TSR domain-containing proteins’. These pathways converge on airway remodeling mechanisms, including ECM deposition, elastic fiber dynamics, cell signaling and adhesion. Across all seven pathways, higher pGRSs were associated with imaging phenotypes suggestive of greater airway remodeling and inflammation. Notably, the ‘Signaling by Receptor Tyrosine Kinases (RTK)’ pGRS was uniquely associated with WA% alone (β = 0.526, 95% CI [0.276, 0.776], P_BH-adjusted_ = 3.33 × 10^-4^), whereas the remaining six airway-related pathways were also associated with at least one emphysema severity related CT metric.

**Figure 2:**
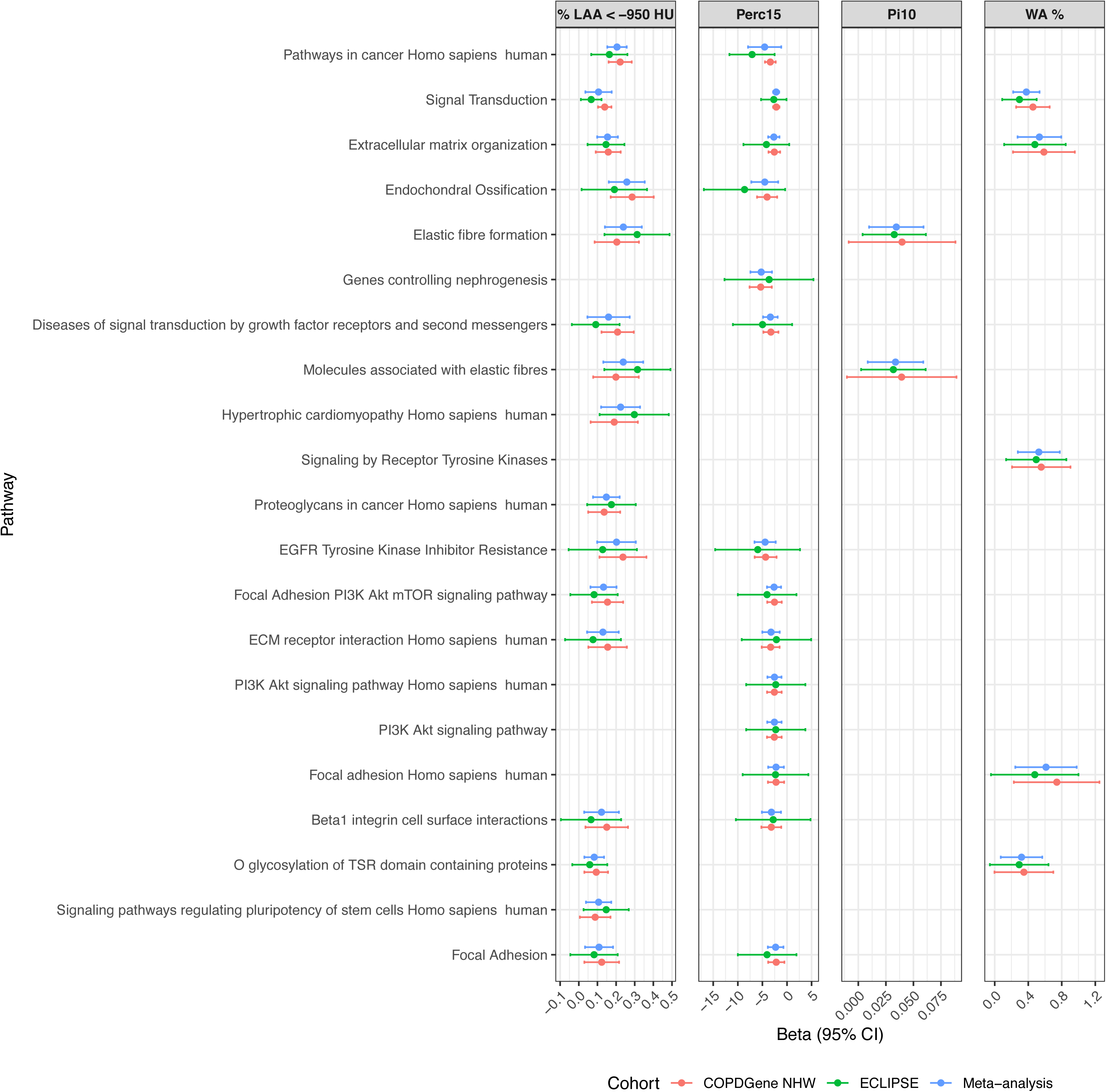
Multivariable testing of pathway-specific genetic risk scores (pGRSs) with CT-derived metric in NHW participants. Models were adjusted for age, sex, current smoking status, pack-years of smoking, CT scanner, and principal components of genetic ancestry. Higher GRS scores are associated with lower FEV_1_/FVC. In the meta-analysis, 21 pGRSs were significantly associated with subtype-specific outcomes after adjusting for multiple comparisons (Benjamini-Hochberg (BH) false discovery rate (FDR) < 0.05). COPDGene = Genetic Epidemiology of COPD study. ECLIPSE = Evaluation of COPD Longitudinally to Identify Predictive Surrogate Endpoints study. NHW = non-Hispanic white. All ECLIPSE participants are European ancestry. CI = confidence interval. Note that higher % LAA < -950 HU and lower Perc15 both correspond to greater amounts of emphysema.

Overall, 20 of the 21 associated pathways were linked to emphysema severity. Fifteen pathways were emphysema-specific, including nine pathways associated with both % LAA< -950 HU and Perc15 (‘Pathways in cancer Homo sapiens human’, ‘Endochondral Ossification’, ‘Endochondral Ossification with Skeletal Dysplasias’, ‘Disease of signal transduction by growth factor receptors and second messengers’, ‘EGFR Tyrosine Kinase Inhibitor Resistance’, ‘ Focal Adhesion P13K Akt mTOR signaling pathway’, ‘ECM receptor interaction Homo sapiens human’, ‘Beta1 integrin cell surface interactions’ and ‘ Focal Adhesion’). Three pathways were associated only with % LAA< -950 HU (‘Hypertrophic cardiomyopathy Homo sapiens human’, ‘Proteoglycans in cancer Homo sapiens human’ and ‘Signaling pathways regulating pluripotency of stem cells Homo sapiens human’), and three pathways were associated only with Perc15 (‘Genes controlling nephrogenesis’, ‘P13K Akt signaling pathway Homo sapiens human’ and ‘P13K Akt signaling pathway’). For all emphysema-related findings, higher pGRSs were associated with CT imaging phenotypes suggestive of greater emphysema severity.

The ‘O.glycosylation_of_TSR_domain.containing_proteins’ pathway was associated with increased wall area thickness consistent with airflow obstruction, % LAA< -950 HU indicating emphysema severity, and more upper lobe emphysema (% LAA < -950 HU Upper:Lower Lobe ratio (P_BH-adjusted_ = 0.00275, **Table S3**)).

Pairwise correlations among pGRSs in COPDGene NHW participants are shown in Figure 3a. Figure 3b demonstrates distributions across COPDGene NHW participants of specific pGRSs associated with emphysema measures in both cohorts, and shows that individuals may have concordant or discordant pGRS profiles between different pathways. Figure S2 presents cohort-specific heatmaps of association Z scores for COPDGene NHW and ECLIPSE.

**Figure 3.**
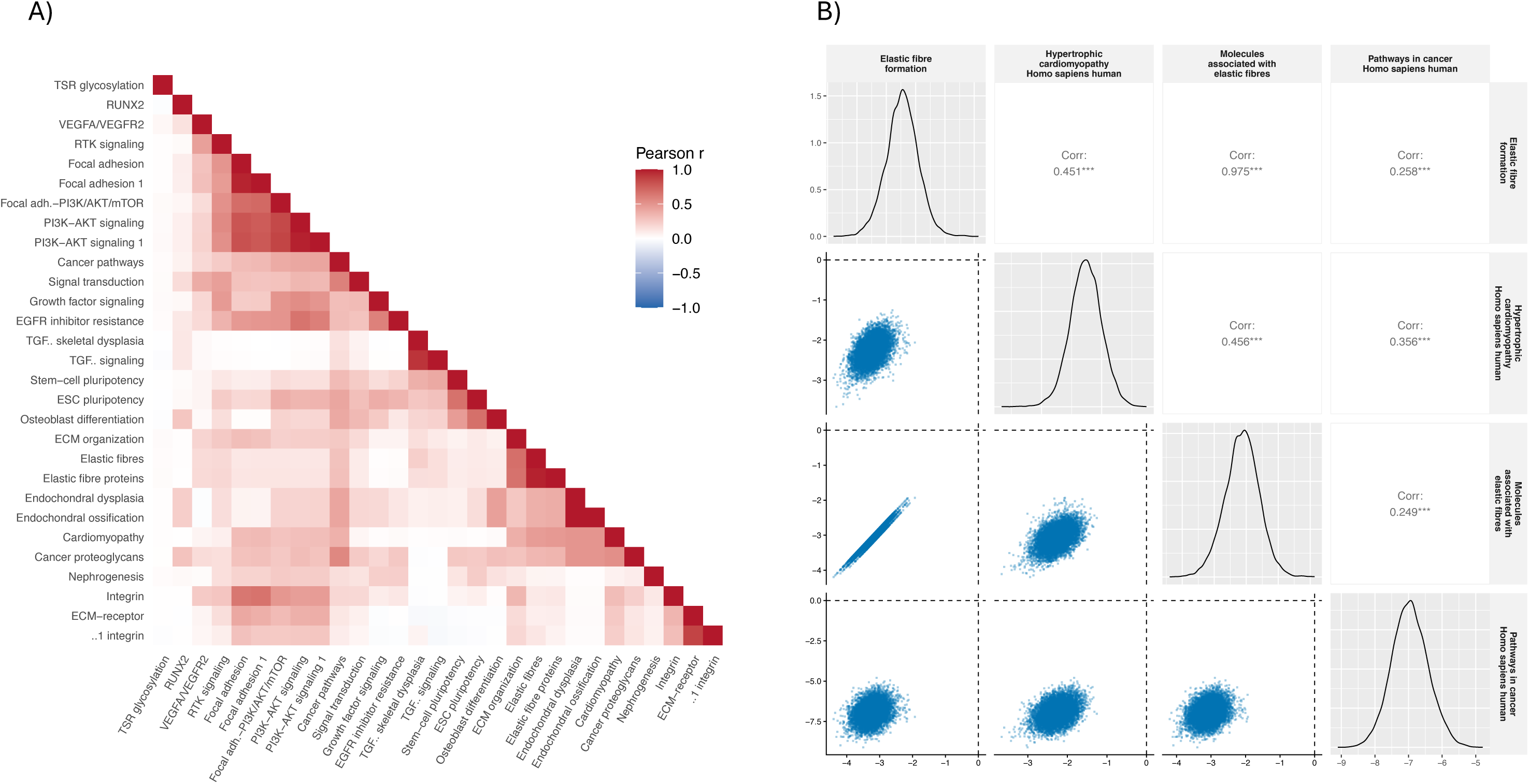
Correlations and individual-level comparisons of pathway genetic risk scores in COPDGene non-Hispanic White participants. (a) Pairwise Pearson correlation matrix of pathway genetic risk scores, arranged by hierarchical clustering. (b) Pairwise comparisons (Pearson correlations) of standardized pathway genetic risk scores for selected biological pathways associated with emphysema measures in both cohorts. Each point represents one participant; scores were standardized within the analysis sample to facilitate comparison across pathways.

We did not observe significant associations with FEV1 decline, mortality, or exacerbations after adjusting for multiple comparisons in multivariable regression analyses.

### Association of pGRSs with measures of emphysema and airway pathology in AA participants

In COPDGene AA participants, we found that a higher pGRS of “Endochondral Ossification with Skeletal Dysplasia” pathway was significantly associated with lower Perc15 (β = -7.77, 95% CI [-11.3, -4.21], P_BH-adjusted_ = 1.10 × 10^-3^, **Table S2**), consistent with greater CT-defined emphysema severity. Full results for COPDGene AA are presented in Table S2; compared to European ancestry-based meta-analyses, 79 of 116 (68%) associations demonstrated concordant directions of effects and with a Pearson correlation coefficient of 0.755 (p < 2.2 × 10^-16^).

### Proteomic associations with pGRSs

For pGRSs significantly associated with outcomes in meta-analysis, we performed pGRS-protein association analyses in UK Biobank and identified 27 unique proteins across 19 different pGRSs (**Table S4**). ITGAV, ITGA2, and AGER were the most frequently significantly associated proteins, while LTBP3, PNLIPRP1, and SCGB3A2 had the largest absolute effects sizes. In sensitivity analyses, we performed pGRS-protein association analyses in UK Biobank with additional adjustment for smoking status and identified 30 unique proteins across 19 different pGRSs (**Table S5**). Again, ITGAV, ITGA2, and AGER were the most frequently significantly associated proteins, while LTBP3, PNLIPRP1, and SCGB3A2 had the largest absolute effect sizes.

## Discussion

We analyzed nearly 12,000 individuals from two smoking-enriched cohorts with quantitative CT imaging variables and identified genetically implicated pathways associated with airway pathology and emphysema. By partitioning genetic variants from the largest GWAS of lung function to date^13^, we identified a subset of variants potentially informing genetic risk for airway-predominant and emphysema-predominant subtypes. Our findings highlight shared and divergent biological mechanisms that contribute to COPD heterogeneity. We found pathways and proteins previously implicated in emphysema pathogenesis and identified pathways with less well-described roles in both emphysema and airway pathology. Together, these results provide a more nuanced framework for understanding the genetic basis of COPD heterogeneity than global polygenic risk scores alone.

Pathway GRSs provide a complementary extension to conventional genome-wide polygenic risk scores by aggregating risk across variants within defined biological pathways. This approach captures etiological heterogeneity that is often obscured by genome-wide PRS, enabling individuals with similar overall genetic liability to be distinguished by distinct pGRS profiles that reflect different underlying biological mechanisms. The implications of pGRSs therefore extend beyond risk prediction alone. In particular, pGRS profiles may support stratification of prevention strategies, clinical monitoring and therapeutic approaches. Such stratification could be especially valuable in COPD, a condition characterized by substantial heterogeneity, where uniform care pathways have yielded limited success^24^. Although challenges remain for clinical implementation, our findings demonstrate how genetic variation can link disease risk to underlying biological mechanisms and lays the groundwork for future precision therapeutic interventions.

An additional potential application is to distinguish individuals who have similar aggregate genetic susceptibility but different distributions of risk across biological pathways. Shrine et al. previously illustrated concordant and discordant pathway GRS profiles in a population-based setting. Demonstrating such profiles within cohorts enriched for COPD extends this observation to a clinically relevant population. This observation is consistent with potential to stratify care pathways according to unique pGRS profiles, although the present study does cannot establish that pGRS-guided treatment selection improves outcomes and further research would be required to establish the role of pGRSs alongside other predictors.

For emphysema, we identified genetic signals implicating β1 integrin pathways and extracellular matrix remodeling. Follow-up proteomic analyses highlighted ITGAV, which encodes the αv integrin subunit required for formation of the αvβ6 heterodimer. In murine models, loss of αvβ6 function (*itgb6* null mice) impairs activation of TGF-β signaling and leads to age-related emphysema^25^. Additional studies show that this integrin-mediated regulation of the TGF-β pathway regulates fibroblast-driven immune and fibrotic responses in COPD^26^. Together, these findings suggest that ITGAV and the αvβ6 integrin complex may represent important contributors to emphysema pathogenesis. Our genetic and proteomic analyses also identified *AGER* as an important genetic contributor to emphysema. *AGER* is one of the most highly replicable GWAS loci in studies of COPD^27^, emphysema, and lung function^13^, and it encodes sRAGE, a protein with substantial prior evidence supporting its role as an emphysema biomarker^28,29^.

There were several unexpected and potentially novel findings. One finding was that a higher endochondral ossification pGRS was associated with emphysema-related CT measures. Endochondral ossification, including pulmonary ossification, is rare and is typically observed in the context of diffuse parenchymal lung diseases. Whether this association reflects a subgroup of individuals with emphysema characterized by heightened or aberrant inflammatory and remodeling responses warrants further systematic investigation. We also observed associations of cancer-related pathways and hypertrophic cardiomyopathy (HCM)-related pathway with emphysema measures. The association of cancer-related pathways could allude to the causal links between smoking with both cancer and COPD^30,31^. HCM is a genetic condition characterized by a thickened stiff left ventricle due to myocyte hypertrophy and fibrosis^32^. Although opposing genetic effects in idiopathic pulmonary fibrosis and COPD have been reported^33^, the increased HCM pGRS with emphysema may allude to a subset of patients with fibrotic processes; these patients might be the subset that eventually develop combined emphysema and pulmonary fibrosis, though further investigation is needed. Several emphysema-specific pathways in our analysis converge on P13K-Akt-mTOR, consistent with roles in cell survival, inflammatory processes, and repair^34^. Numerous approved P13K/AKT/mTOR inhibitors make this pathway appealing for drug repurposing. While the risks of these drugs, such as immune suppression, may not justify treatment in most COPD patients^35^, the risk-to-benefit ratio may favor treatment in a subset of patients with the appropriate genetic risk profile.

We identified seven pathways associated with CT measures of airway pathology, pointing to biological processes involved in airway remodeling, loss of elastic recoil, and parenchymal destruction. These results highlight the interplay between emphysema and airway disease, where loss of elastic recoil and reduced parenchymal tethering can influence airway measurements and complicate interpretation of airway-predominant phenotypes. Despite this complexity, our analysis identifies potential druggable targets that may contribute to both airway remodeling (increasing Pi10 or WA%) and parenchymal destruction (increasing %LAA < −950 HU or decreasing Perc15) in COPD. Notably, the “Signaling by Receptor Tyrosine Kinases” pathway, associated with increased WA%, suggests involvement of epithelial repair and fibroblast activation processes, for which several approved tyrosine kinase inhibitors exist, although their use may also be limited by the risk of adverse effects^36,37^.

Several limitations of our study should be considered. First, the CT-derived measures used here capture disease burden at the whole-lung level and may therefore obscure substantial regional and lobar heterogeneity. Consequently, these global measures may underestimate biological heterogeneity and mechanistic difference across individuals. Second, many of the pathway scores and phenotypes (such as lung function, airway wall measures, and emphysema), are correlated, reflecting substantial overlap among pathway definitions and COPD pathology. Further refinement into smaller, more biologically distinct and interpretable pathways will be important, along with validation in prospective cohort and through molecular approaches. Third, the sample sizes here with deeply phenotyped cigarette smokers enriched for COPD are an order of magnitude less than in the discovery cohorts, particularly for non-European ancestry populations, highlighting the need for larger and more diverse datasets to ensure broader generalizability. Fourth, collider bias is a potential concern given the use of smoking-enriched cohorts. However, we did not condition on FEV1/FVC and instead analyzed continuous measures of emphysema and airway wall thickness in individuals with structural lung abnormalities. Finally, the optimal ways to develop and apply pathway genetic risk scores are still being elucidated.

In conclusion, our findings demonstrate the potential of pathway-based genetic risk scores to refine disease subtyping and mechanistic understanding in COPD heterogeneity. Together, this work represents the potential for a step toward translating polygenic risk scores into more biologically interpretable and clinically actionable precision medicine for COPD. Future studies should test whether reproducible individual-level pGRS profiles predict differential disease trajectories or treatment response, beyond global genetic risk and established clinical measures.

## Data Availability

All data produced in the present study are available upon reasonable request to the authors

https://dbgap.ncbi.nlm.nih.gov/beta/study/phs000179.v7.p2

## Author Contributions

Study Design: Matthew Moll, Jing Chen, Martin Tobin, Michael H. Cho.

Acquisition, analysis, or interpretation of the data: Matthew Moll, Jing Chen, Courtney Tern, Martin Tobin, Michael H. Cho.

Critical revision of the manuscript for important intellectual content: All authors

Statistical analysis: Matthew Moll, Jing Chen, Courtney Tern.

Obtained funding: Martin Tobin, Michael H. Cho

---

**Figure S1.**
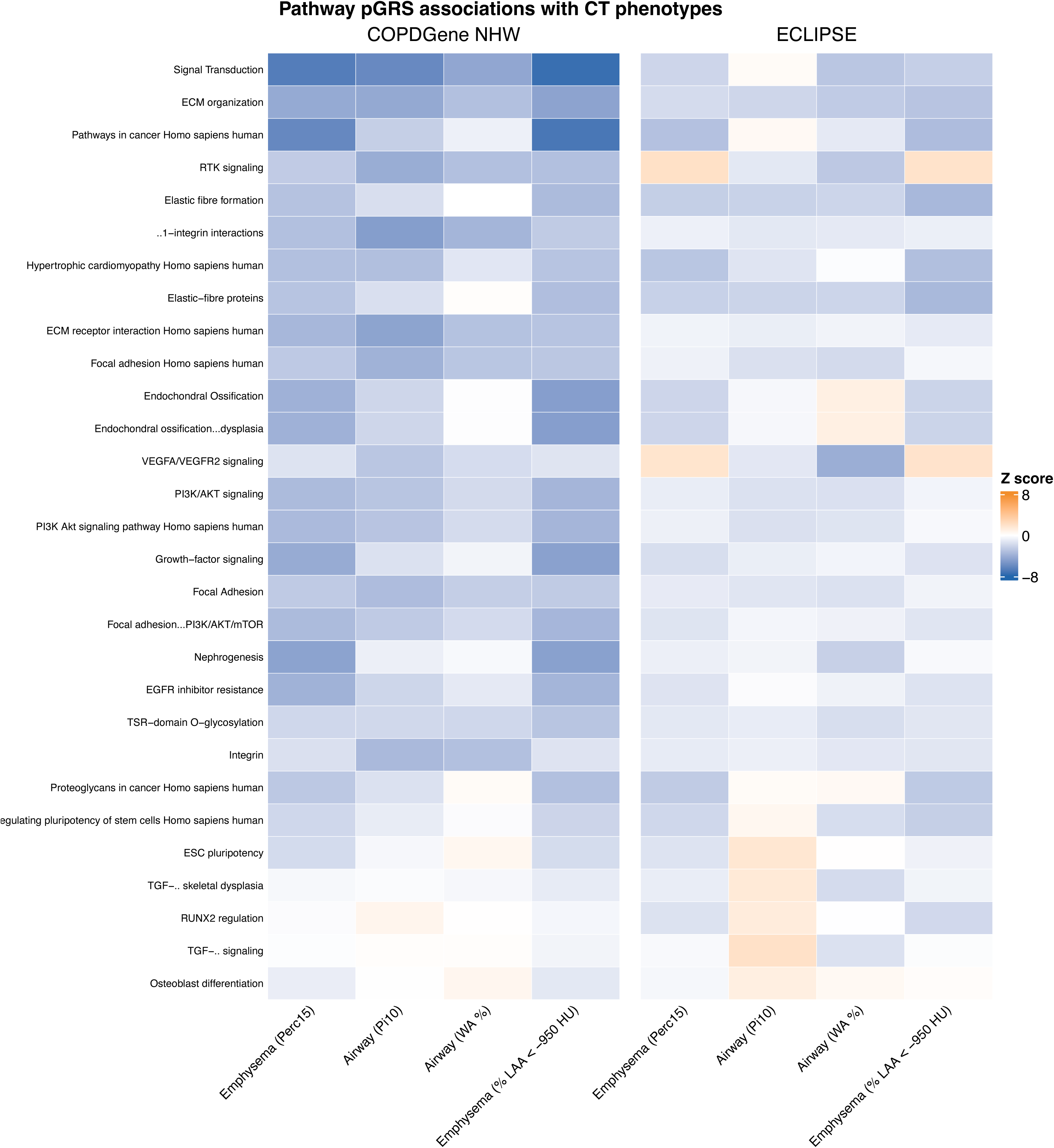
Heatmaps showing the Z scores of each pathway GRS with each outcome in COPDGene NHW and ECLIPSE. Multivariable models were constructed using linear regression, adjusting for age, sex, current smoking status, pack-years of smoking, CT scanner type, and principal components of genetic ancestry.

## References

1. Vos, T. et al. Global burden of 369 diseases and injuries in 204 countries and territories, 1990&#x2013;2019: a systematic analysis for the Global Burden of Disease Study 2019. The Lancet 396, 1204–1222 (2020).

2. Agusti, A. et al. Characterisation of COPD heterogeneity in the ECLIPSE cohort. Respir Res 11, 122 (2010).

3. Castaldi, P.J. et al. Do COPD subtypes really exist? COPD heterogeneity and clustering in 10 independent cohorts. Thorax 72, 998–1006 (2017).

4. Castaldi, P.J. et al. Cluster analysis in the COPDGene study identifies subtypes of smokers with distinct patterns of airway disease and emphysema. Thorax 69, 415–22 (2014).

5. Han, M.K. et al. Chronic obstructive pulmonary disease exacerbations in the COPDGene study: associated radiologic phenotypes. Radiology 261, 274–82 (2011).

6. Van Tho, N. et al. A mixed phenotype of airway wall thickening and emphysema is associated with dyspnea and hospitalization for chronic obstructive pulmonary disease. Ann Am Thorac Soc 12, 988–96 (2015).

7. Parr, D.G., Stoel, B.C., Stolk, J. & Stockley, R.A. Validation of computed tomographic lung densitometry for monitoring emphysema in alpha1-antitrypsin deficiency. Thorax 61, 485–90 (2006).

8. Boueiz, A. et al. Lobar Emphysema Distribution Is Associated With 5-Year Radiological Disease Progression. Chest 153, 65–76 (2018).

9. Palmer, L.J. et al. Familial aggregation and heritability of adult lung function: results from the Busselton Health Study. Eur Respir J 17, 696–702 (2001).

10. Wilk, J.B. et al. A genome-wide association study of pulmonary function measures in the Framingham Heart Study. PLoS Genet 5, e1000429 (2009).

11. Choi, S.W., Mak, T.S.-H. & O’Reilly, P.F. Tutorial: a guide to performing polygenic risk score analyses. Nature Protocols 15, 2759–2772 (2020).

12. Moll, M. et al. Chronic obstructive pulmonary disease and related phenotypes: polygenic risk scores in population-based and case-control cohorts. Lancet Respir Med 8, 696–708 (2020).

13. Shrine, N. et al. Multi-ancestry genome-wide association analyses improve resolution of genes and pathways influencing lung function and chronic obstructive pulmonary disease risk. Nature Genetics 55, 410–422 (2023).

14. Regan, E.A. et al. Genetic epidemiology of COPD (COPDGene) study design. Copd 7, 32–43 (2010).

15. Vestbo, J. et al. Evaluation of COPD Longitudinally to Identify Predictive Surrogate End-points (ECLIPSE). Eur Respir J 31, 869–73 (2008).

16. Sun, B.B. et al. Plasma proteomic associations with genetics and health in the UK Biobank. Nature 622, 329–338 (2023).

17. Graham, B.L., et al. Standardization of Spirometry 2019 Update. An Official American Thoracic Society and European Respiratory Society Technical Statement. Am J Respir Crit Care Med 200, e70–e88 (2019).

18. Quanjer, P.H. et al. Multi-ethnic reference values for spirometry for the 3-95-yr age range: the global lung function 2012 equations. Eur Respir J 40, 1324–43 (2012).

19. Bhatt, S.P. et al. Imaging Advances in Chronic Obstructive Pulmonary Disease. Insights from the Genetic Epidemiology of Chronic Obstructive Pulmonary Disease (COPDGene) Study. Am J Respir Crit Care Med 199, 286–301 (2019).

20. Parr, D.G., Sevenoaks, M., Deng, C., Stoel, B.C. & Stockley, R.A. Detection of emphysema progression in alpha 1-antitrypsin deficiency using CT densitometry; methodological advances. Respir Res 9, 21 (2008).

21. Benjamini, Y. & Hochberg, Y. Controlling the False Discovery Rate: A Practical and Powerful Approach to Multiple Testing. Journal of the Royal Statistical Society. Series B (Methodological) 57, 289–300 (1995).

22. Vestbo, J. et al. Changes in Forced Expiratory Volume in 1 Second over Time in COPD. New England Journal of Medicine 365, 1184–1192 (2011).

23. Moll, M. et al. Machine Learning and Prediction of All-Cause Mortality in COPD. Chest 158, 952–964 (2020).

24. Cho, M.H., Hobbs, B.D. & Silverman, E.K. Genetics of chronic obstructive pulmonary disease: understanding the pathobiology and heterogeneity of a complex disorder. The Lancet Respiratory Medicine 10, 485–496 (2022).

25. Morris, D.G. et al. Loss of integrin alpha(v)beta6-mediated TGF-beta activation causes Mmp12-dependent emphysema. Nature 422, 169–73 (2003).

26. Kitamura, H. et al. Mouse and human lung fibroblasts regulate dendritic cell trafficking, airway inflammation, and fibrosis through integrin αvβ8-mediated activation of TGF-β. J Clin Invest 121, 2863–75 (2011).

27. Sakornsakolpat, P. et al. Genetic landscape of chronic obstructive pulmonary disease identifies heterogeneous cell-type and phenotype associations. Nat Genet 51, 494–505 (2019).

28. Pratte, K.A. et al. Soluble receptor for advanced glycation end products (sRAGE) as a biomarker of COPD. Respir Res 22, 127 (2021).

29. Sin, S., Lim, M.N., Kim, J., Bak, S.H. & Kim, W.J. Association between plasma sRAGE and emphysema according to the genotypes of AGER gene. BMC Pulm Med 22, 58 (2022).

30. Forder, A. et al. Mechanisms Contributing to the Comorbidity of COPD and Lung Cancer. Int J Mol Sci 24(2023).

31. Durham, A.L. & Adcock, I.M. The relationship between COPD and lung cancer. Lung Cancer 90, 121–7 (2015).

32. Frey, N., Luedde, M. & Katus, H.A. Mechanisms of disease: hypertrophic cardiomyopathy. Nat Rev Cardiol 9, 91–100 (2011).

33. Hobbs, B.D. et al. Genetic loci associated with chronic obstructive pulmonary disease overlap with loci for lung function and pulmonary fibrosis. Nat Genet 49, 426–432 (2017).

34. Moradi, S. et al. PI3K signalling in chronic obstructive pulmonary disease and opportunities for therapy. J Pathol 254, 505–518 (2021).

35. Wang, C. et al. Progress in the mechanism and targeted drug therapy for COPD. Signal Transduction and Targeted Therapy 5, 248 (2020).

36. Shah, D.R., Hart, S.P. & Sykes, D.L. Tyrosine Kinase Inhibitors and Interstitial Lung Disease: A Disproportionality Analysis Using the European Post-marketing EudraVigilance Database. Drugs - Real World Outcomes 12, 593–606 (2025).

37. Defnet, A.E., Hasday, J.D. & Shapiro, P. Kinase inhibitors in the treatment of obstructive pulmonary diseases. Curr Opin Pharmacol 51, 11–18 (2020).

